# Detection of Shamonda Virus RNA in Bovine and Caprine Milk and Slaughterhouse Wastewater

**DOI:** 10.64898/2026.12.28.26371596

**Authors:** Ignasi Estarlich-Landajo, Sandra Martínez-Puchol, Marta Rusiñol, Xavier Fernandez-Cassi, Sílvia Bofill-Mas

## Abstract

Shamonda virus RNA was detected by in-house developed PCR assays in bovine and caprine bulk tank milk and bovine/ovine slaughterhouse wastewater in Catalonia, Spain, during October-December 2026. Sequencing of bovine milk samples identified the European EU1 clade, supporting bulk tank milk and slaughterhouse wastewater monitoring as early-warning surveillance tools.

## Introduction

Shamonda virus (SHAV), a *Culicoides*-borne *Orthobunyavirus* of the Simbu serogroup, has been associated with reproductive disorders, milk production reduction, and congenital malformations in ruminants (1). Initially isolated in Nigeria in 1965 (2), SHAV emerged in European livestock in 2026 (3,4), with two European clades described (5). Reports of SHAV antibodies in human blood donations and a fatal infection in an immunocompromised patient highlight the need for a One Health approach to investigate viral circulation in animal populations and assess potential routes of transmission to humans (6,7). SHAV RNA was investigated in raw bovine and caprine bulk tank milk and slaughterhouse wastewater for monitoring viral circulation in livestock populations.

## Materials and Methods

During Autum 2026, we collected 5 bovine and 1 caprine bulk tank milk samples from 3 dairy farms and 9 wastewater samples from 2 slaughterhouses processing cattle and sheep. For milk, nucleic acids were extracted from 400 µL raw milk with the MagMAX Prime Viral/Pathogen kit (Thermo Fisher Scientific). For wastewater samples, 2 hours-composite samples were collected with torpedo passive samplers containing 2 nitrocellulose membranes from which viruses were eluted with 1.2 mL glycine 0.25 M (pH 9.5) and nucleic acids were extracted with the MagMAX Wastewater Ultra Nucleic Acid Isolation Kit (Thermo Fisher Scientific) according to manufacturer’s instructions.

SHAV RNA was detected using an in-house SHAV-EU1/EU2 M-segment-specific reverse transcription quantitative PCR (RT-qPCR) assay, with samples considered positive at Cq values <40, and nested RT-PCR assays targeting the S and M segments developed in this study (Appendix Table). Selected amplicons underwent Sanger sequencing and analysis in Geneious 9.1.8. The bovine milk sample with the lowest quantification cycle (Cq) underwent sequence-independent single-primer amplification (8), Twist Comprehensive Virus panel target enrichment, and Illumina NextSeq 500 sequencing (2 × 150 bp). Reads were analyzed with SeqtoID platform (9).

## Results

Two of 5 bovine milk samples were positive (Cq 27.97 and 39.43), as well as the caprine milk sample tested (Cq 39.22) (Figure 1). SHAV RNA was detected in bulk tank milk from all three farms. Only one farm reported clinically affected animals, in which SHAV infection had been confirmed by laboratory testing of individual animal samples. At the time of sampling, in the other two farms, neither clinical signs suggestive of SHAV infection nor prior suspicion of viral circulation had been reported.

**Figure 1.**
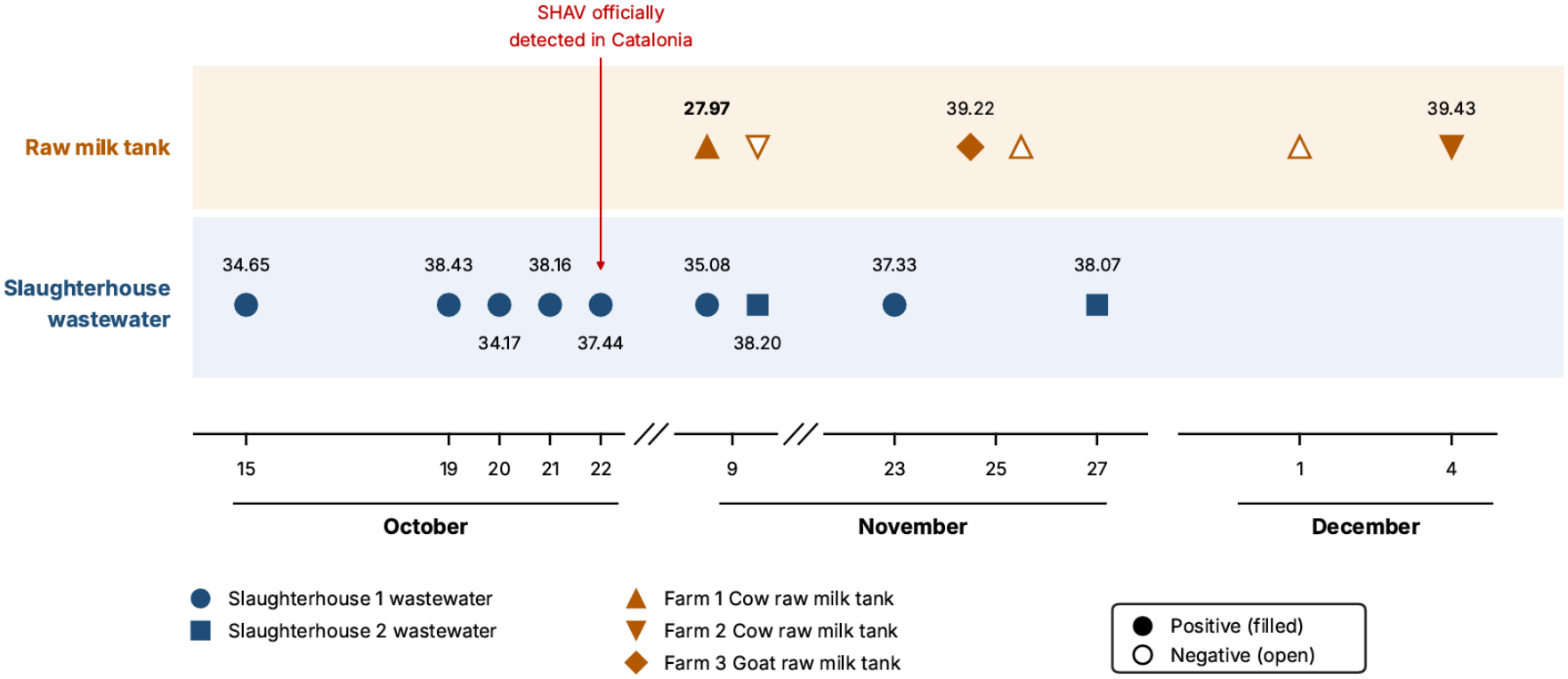
Timeline of slaughterhouse wastewater and bulk tank milk sampling in Catalonia, Spain, 2026. Filled symbols indicate SHAV RNA-positive samples; open symbols indicate negative samples. Numbers show RT-qPCR Cq values.

S- and M-segment amplicons from the bovine milk sample with Cq 27.97 were sequenced. BLASTn analysis of the Sanger-derived S- and M-segment sequences identified matches with SHAV reference sequences PZ831163.1 and OZ502472.1, respectively. Target-enriched sequencing recovered S-, M-, and L-segment contigs of 797, 399, and 443 bp, respectively. All three contigs showed 100% nucleotide identity and 100% query coverage with SHAV reference sequences PZ831163.1 (S), OZ502472.1 (M), and QB221921.1 (L). The S contig covered approximately 95.2% of the 837-bp S segment. Analysis of the M sequences supported assignment to European clade EU1.

All slaughterhouse wastewater samples analyzed were SHAV RNA-positive by the specific M-segment RT-qPCR (Cq 34.65-38.43) (Figure 1). Selected low-Cq samples were confirmed by S-segment nested RT-PCR and Sanger sequencing.

## Discussion and conclusions

Although SHAV RNA presence was reported in water buffalo raw milk in southern Italy (10), to our knowledge, this is the first report of its detection in bovine and caprine milk. In this study, SHAV RNA was unexpectedly detected in milk samples from all three farms tested, with only one farm reporting symptomatic animals and positive SHAV laboratory testing of individual animal samples. Even though the potential infectiousness of SHAV in the studied samples needs to be further evaluated, the analysis of bulk tank milk may serve as a useful approach to study the circulation of SHAV in farms even in the absence of clinical signs.

On the other hand, while the first SHAV detection reported in Catalonia was made on 22 October 2026 (11), the first positive slaughterhouse wastewater sample had been collected on 15 October, seven days earlier highlights the early-warning potential of this approach. This initial early warning signal was not an isolated event, as three additional positive signals were subsequently reported before 22 October. Taken together, these findings and the different geographical origins of the slaughtered animals suggest a wider circulation of SHAV among Spanish herds.

Given the concerns that this pathogen raises for both animal and human health, we report, for the first time, its detection in bovine and caprine milk suggesting wide presence in bulk tanks. Although the implications for human health remain uncertain, particularly since the infectivity of the detected viral RNA has not yet been established, these findings highlight the potential of bulk tank milk monitoring as a surveillance tool to assess viral presence at farm level. Furthermore, the detection of viral RNA in slaughterhouse wastewater, also reported in this study, may provide an early-warning surveillance tool to investigate viral circulation at a broader geographical scale. Together, these approaches may contribute to a better understanding of virus transmission at the animal-human interface and support integrated One Health surveillance strategies.

## Acknowledgments and declarations

**Acknowledgments**

We thank Diana Ramírez and Joana Bordas (Institut de Recerca i Tecnologia Agroalimentàries [IRTA]) and the participating farmers and slaughterhouse staff for their assistance with sample collection.

This study was supported by the Agencia Estatal de Investigación (10.13039/501100011033) through the VIRTRACK project (PID2024-159580OB-I00). Ignasi Estarlich-Landajo received a doctoral fellowship from the Agència de Gestió d’Ajuts Universitaris i de Recerca (AGAUR; 10.13039/501100003030; 2025 STEP 00181). Sílvia Bofill-Mas is a Serra-Hunter fellow at the University of Barcelona. The funders had no role in study design, data collection and analysis, decision to publish, or manuscript preparation.

## Data Availability

The nucleotide sequences generated in this study have been deposited in GenBank under accession numbers QB446018 and QB446019 (S segment) and QB446020 (M segment).

## Conflicts of Interest

The authors declare no conflicts of interest.

## Ethics Statement

This study involved no experimental procedures, interventions, or handling of live animals. Samples were collected from bulk tank milk and slaughterhouse wastewater during routine agricultural and slaughterhouse activities. Therefore, no animal experimentation or specific animal ethics approval was required.

## Use of Artificial Intelligence

ChatGPT (OpenAI) was used to assist with language editing and improve manuscript clarity and readability. All authors reviewed and edited the resulting text and take full responsibility for the manuscript’s content.

## Notes

### Competing Interest Statement

The authors have declared no competing interest.

