## Appendix table for "Detection of Shamonda Virus RNA in Bovine and Caprine Milk and Slaughterhouse Wastewater"

**Appendix table:** Oligonucleotide sequences and thermal conditions of the molecular assays developed and used for the detection and confirmation of Shamonda virus Europe 1 and 2 (SHAV-EU1 and SHAV-EU2).

The table provides the primer and probe sequences, final concentrations, melting temperatures (Tm), expected amplicon sizes and thermal cycling conditions for the M-segment (RT)qPCR assay and the S- and M-segment nested (RT)PCR assays. Degenerate nucleotide positions are indicated using IUPAC ambiguity codes. (RT)-qPCR: reverse transcription quantitative PCR; (RT)-nPCR: reverse transcription nested PCR.

| Assay | Segment | Primer | Sequence | Conc (µM) | Tm | Size | Thermal profile |
|---|---|---|---|---|---|---|---|
| (RT)-qPCR | M | Sha_F | ACATGATTRMATCTAGCGTTACAT | 0,4 | 57-60 | 98 bp | 50 ºC - 1h; 95 ºC - 3 min; 45 x (95 ºC - 15 s, 58 ºC - 15 s, 60 ºC - 1 min) |
| | | Sha_R | AGAAAAGTRCCCATRTGATCTGA | 0,4 | 58-61 | | |
| | | Sha_P | FAM-TGTTAAAGAYTGGCATGATTGCAAYCCAA-BHQ1 | 0,2 | 65-67 | | |
| (RT)-nPCR | S | Sha_S_Fo | ACCACAACGGAATGCAGCTA | 0,5 | 58 | 336 bp | 95 ºC - 3 min; 45 x (95 ºC - 30s, 55 ºC - 30s, 72 ºC - 45s); 72 ºC - 10 min; 4ºC - ∞ |
| | | Sha_S_Ro | ATCTGAGCACTAGCTTCRGC | 0,5 | 58-60 | | |
| | | Sha_S_Fi | GAGGTCGGGTATGTGGCATT | 0,5 | 60 | 272 bp | 95 ºC - 3 min; 45 x (95 ºC - 30s, 55 ºC - 30s, 72 ºC - 45s); 72 ºC - 10 min; 4ºC - ∞ |
| | | Sha_S_Ri | TAGCCTTGCATGTRTCAGCA | 0,5 | 56-58 | | |
| (RT)-nPCR | M | Sha_M_Fo | TTCGTATCGCYTCAGTTTTAGCACA | 0,5 | 59-61 | 427 bp | 95 ºC - 3 min; 45 x (95 ºC - 30s, 55 ºC - 30s, 72 ºC - 1 min); 72 ºC - 10 min; 4ºC - ∞ |
| | | Sha_M_Ro | TAATAGAATAATGGTTAAGATTGGTAGA | 0,5 | 60 | | |
| | | Sha_M_Fi | CTATCATGATRTGCTTACCATTGA | 0,5 | 58-60 | 385 bp | 95 ºC - 3 min; 45 x (95 ºC - 30s, 54 ºC - 30s, 72 ºC - 1 min); 72 ºC - 10 min; 4ºC - ∞ |
| | | Sha_M_Ri | GTTAAGATTGGTAGAAGTCAATTCTA | 0,5 | 60 | | |
